# Feasibility Clinical Trial of a Cardiovascular Health Intervention for Young Adults with Suboptimal Cardiometabolic Health: Support Your Heart Study Protocol

**DOI:** 10.64898/2026.11.30.26369266

**Authors:** Carmen P. Ortega-Santos, Erika Coronel, Dana Hergenrother, Megan A. Jones, Tim O’Neal, Adam Ciarleglio, Loretta DiPietro, Melissa Napolitano

**Affiliations:** Department of Exercise and Nutrition Sciences, Milken Institute School of Public Health, 950 New Hampshire Ave, Washington, DC 20052, USA; Department of Prevention and Community Health, Milken Institute School of Public Health, The George Washington University, 950 New Hampshire Ave, Washington, DC 20052, USA; Department of Biostatistics and Bioinformatics, Milken Institute School of Public Health, The George Washington University, Washington, DC, USA; College of Education and Human Development, University of Mary Washington, 1301 College Avenue, Fredericksburg, VA 22401, USA

**Keywords:** Cardiovascular health, Protocol, Clinical trial, Mental Health, Coaching, LE8

## Abstract

**Background:** Cardiovascular disease (CVD) affects nearly 50% of US adults, and although prevalence has remained stable for two decades, acute cardiac events have increased among young adults. Seven of every 10 cases of CVD could be prevented by managing lifestyle factors. The American Heart Association’s (AHA) introduction of Life’s Essential 8 (LE8) reflects a shift towards health promotion and preservation across the life course rather than disease treatment. Only 27% of young adults meet the threshold for ideal cardiovascular health. These metrics still omit psychosocial factors associated with adverse cardiovascular outcomes. Currently, no intervention studies address the impact of social isolation and/or loneliness on cardiovascular health among young adults.

**Methods:** This project evaluates the feasibility and acceptability of a telephone-delivered, health-coach-led behavioral intervention designed to improve LE8 metrics alongside social isolation, loneliness, and stress, in young adults (ages 18–39). Phase 1 includes co-development of *Support Your Heart* (SYH) and a single-arm, 12-week pre-pilot study (*n*=20). To minimize costs and maximize acceptability, SYH utilizes the AHA’s standard of practice to address LE8, *MyLifeCheck*©. Feasibility metrics include acceptability, satisfaction, adherence, and retention. Phase 2 is a pilot randomized feasibility trial (*n*=50) comparing SYH to *MyLifeCheck*© over 6 months.

**Ethics and dissemination:** The George Washington University Institutional Review Board (IRB) approved the study (IRB IDs: NCR256514 Phase 1 and NCR267733 Phase 2). The content analysis results will be available through a publicly available repository (dbGaP). We will also disseminate them in a peer-reviewed journal and at scientific conferences.

**Clinical trial registration:** ClinicalTrials.gov NCT07623733, 2026-06-01

## Introduction

Cardiovascular disease (CVD) is a leading cause of death in the United States and globally, affecting nearly half of USA adults [1,2]. Although overall prevalence has remained stable since 2007, acute cardiovascular events have increased among young adults [3,4]. Because cardiovascular risk factors present in early adulthood predict cardiovascular risk in middle and later life [5], intervention before age 40 is essential. Management of lifestyle factors could prevent seven in ten CVD cases [6].

The American Heart Association (AHA) has shifted its emphasis toward health promotion across the life course rather than disease treatment [7]. This shift is reflected in its cardiovascular health construct [8], introduced as Life’s Simple 7 [9] and updated in 2022 to Life’s Essential 8 (LE8) [7], which clusters modifiable CVD markers into a composite score spanning health behaviors (sleep, physical activity, tobacco use, diet) and health factors (blood glucose, blood lipids, blood pressure, body mass index). Only 27% of young adults meet the threshold for high cardiovascular health [10], and 70% of CVD events are attributable to people with low or moderate cardiovascular health [6].

What remains absent from these metrics are psychosocial constructs linked to CVD. Social isolation, loneliness and stress are emerging as independent risk factors for CVD [11]. Increases in social isolation and decreases in social companionship were documented between 2003 and 2020, with trends most pronounced among young adults [12]. The US Surgeon General has described an epidemic of loneliness and isolation and the urgent need to address social connection and mental health, particularly among young people [13,14]. Yet a 2022 AHA Scientific Statement concluded that no intervention studies had sought to reduce the adverse impact of social isolation or loneliness on cardiovascular or health outcomes [15]. Social isolation, loneliness, and stress are therefore important targets to integrate into cardiovascular health interventions for this age group.

Prior coaching interventions have improved quality of life and stress management. For instance, an eight-week telephone coping skills intervention for patients with advanced lung disease, delivered weekly by a health coach and combining a core stress management curriculum with tailored content based on distress, produced greater well-being, quality of life, and perceived support relative to control [16].

Similarly, Project STRIDE, a tailored telephone intervention grounded in motivational and Social Cognitive Theory constructs, yielded greater moderate-intensity activity at six months [17,18], while related technology-based approaches have shown promising feasibility for diet and weight-related behaviors [19,20]. Building on these protocols, Support Your Heart (SYH) applies a similar telephone protocol coaching approach to improve the AHA’s LE8 indicators.

Consistent with Medical Research Council (MRC) guidance on developing and evaluating complex interventions [21], we separate intervention development from evaluation. Phase 1 co-develops and pre-pilot tests the program with the population it is intended to serve; Phase 2 evaluates the optimized program under randomized conditions. This protocol describes both phases.

## Material and Methods

This study comprises two sequential phases. Phase 1 is a single-arm pre-pilot study in which 20 young adults receive the co-developed program over 12 weeks, with assessments at baseline and weeks 4,8, and 12, followed by individual qualitative interviews. Phase 2 is a 6-month, two-arm randomized pilot trial in which 50 young adults are assigned to receive either the 12-week SYH intervention (n=25) or standard AHA materials alone (n=25). Data will be collected at baseline and weeks 4, 8, 12, and 26. Between phases, the study team, health coaches, investigators, and YAH-AC will meet to review Phase 1 findings and integrate modifications (**Figure 1**).

### Aims and hypothesis

In Phase 1, we will engage a Young Adult Health Advisory Council (YAH-AC) to refine existing telephone protocols to incorporate LE8, social isolation, loneliness, and stress, and will pre-pilot the refined program in a single-arm 12-week study of young adults aged 18 to 39 years with suboptimal cardiovascular health (n=20). Primary outcomes are feasibility and acceptability. We hypothesize that participants will report low intervention burden, high acceptability, and high satisfaction with the program and the health coach. Moreover, we anticipate adherence to be more than 70% of scheduled calls and 80% retention in the program. In Phase 2, we will examine the feasibility and acceptability of the optimized program in a 6-month randomized pilot trial (n=50) comparing SYH with standard AHA materials.

Feasibility and acceptability are again the primary outcomes. Between-arm differences in LE8 score and in stress, loneliness and social isolation will be estimated descriptively to inform the design of a future definitive trial. We hypothesize that participants randomly assigned to Support Your Heart will have improved LE8 scores and lower stress, loneliness, and social isolation than those in the standard condition.

### Participants

Eligible participants who meet the following inclusion criteria will be eligible to participate if they are 1) 18-39 years old, 2) have suboptimal cardiovascular health for at least 2 LE8 risk factors (i.e., inadequate sleep, insufficient physical activity, tobacco/NDS use, elevated body mass index, poor diet, high cholesterol, high blood pressure, and/or elevated HbA1c, and 3) have reliable access to a telephone. **Table 1** presents the inclusion and exclusion criteria. **Table 2** provides eligibility and safety thresholds for each risk factor.

**Table 1.** Inclusion and Exclusion Criteria for Participant Eligibility in the Support Your Heart (SYH) Feasibility Trial.

| **Inclusion Criteria** | **Exclusion Criteria** |
|---|---|
| • Age 18-39 years<br>• Suboptimal cardiovascular health (≥ 2 LE8 risk factors below)<br>o inadequate sleep<br>o insufficient physical activity<br>o tobacco/NDS use<br>o elevated body mass index<br>o poor diet<br>o High cholesterol<br>o high blood pressure<br>o elevated HbA1c | • Major medical condition or chronic disease that would impede physical activity or increase the risk of the intervention<br>• Reported type 1 or type 2 diabetes<br>• Cerebrovascular accident<br>• Systolic blood pressure >180 mmHg or diastolic blood pressure >105 mmHg<br>• HbA1c >6.5%, total<br>• cholesterol >240 mg/dL<br>• Renal disease<br>• Pulmonary disease dependent on oxygen<br>• Recent orthopedic injury<br>• Significant surgery within the last 6 months |

**Table 2.** Screening and Safety Thresholds for Participant Enrollment in the Support Your Heart (SYH) Trial.

| **LE8 Factor** | **Healthy Range** | **Suboptimal Range *(eligible for enrollment)*** | **Safety Threshold** |
|---|---|---|---|
| **Diet** | MEPA Score ≥12 | MEPA Score <12 | - |
| **Physical Activity<sup>\*</sup>** | MVPA Score >90 | MVPA Score ≤90 | Assessed via PARQ Questionnaire |
| **Nicotine Exposure** | Never used or<br>Former User (Quit ≥5 years) | Former user (Quit 1-5 yrs) or currently vaping | - |
| **Sleep *(nightly ave.)*** | 7 to 9 hours | <7 hours or<br>≥10 hours | - |
| **BMI** | <25.0 | 25.0 – 39.9 | ≥40 |
| **Blood Lipids<br>*(Non-HDL cholesterol)*** | <130 mg/dL | 130 – 159 mg/dL | >160 mg/dL |
| **Blood Glucose<br>*(HbA1c)*** | <5.7% | 5.7% – 6.4% | ≥6.5% |
| **Blood Pressure** | <120 / <80 mmHg | 120-179 /<br>80-104 mmHg | ≥180/≥105 mmHg |

*\*MVPA score calculated by [(minutes vigorous activity)\*2 +(minutes moderate activity). HbA1c = glycated hemoglobin; HDL = high-density lipoprotein; LE8 = Life’s Essential 8; MVPA = Moderate to Vigorous Physical activity; MEPA = Mediterranean eating patterns for Americans; PARQ = Physical Activity Readiness Questionnaire.These safety thresholds were set at screening.*

### Recruitment and screening

Participants will be recruited from the George Washington University community and the surrounding Washington, DC region. Recruitment methods will include both university and non-university outlets using appropriately tailored recruitment materials with study branding. We will engage campus-based and regional organizations, including the Public Health Student Association and other departmental groups, to ensure a diverse sample. We will also distribute flyers and hold tabling sessions in spaces young adults frequent, including campus centers, residence halls, fitness centers, and other common areas.

Interested individuals will complete a short online interest form to confirm preliminary eligibility for: 1) age, 2) availability for in-person visits at George Washington University, and 3) self-reported suboptimal health across at least 2 LE8 factors) and to consent to a brief phone screening, during which staff will describe the study in full and answer any questions. Individuals still interested in enrolling will complete a more in-depth screening survey to further assess eligibility, including the Physical Activity Readiness Questionnaire, eating disorder items, and screening items from the Structured Clinical Interview for DSM-IV covering major psychiatric diagnoses. Endorsement of items related to psychosis, schizophrenia, bipolar disorder, substance use, or disordered eating at any point during screening will trigger a follow-up screening conducted by trained staff in consultation with a licensed clinical psychologist, and referral to the university counseling center and community resources where indicated. Participants endorsing other medical exclusionary criteria will be referred to their provider with relevant resources. Individuals passing the online screener then schedule an in-person clinic visit to complete the screening process.

At the in-person clinic visit, staff will review the full written consent with the participant and answer questions before signing. Staff will then confirm eligibility through clinically measured LE8 metrics: BMI, blood pressure, a saliva sample for nicotine testing, and point-of-care testing for cholesterol and blood glucose. Staff will also review the participant’s commitment to joining a research study, including an assessment of competing priorities. Participants exceeding the safety thresholds in **Table 2** will receive appropriate referrals and will not be enrolled. Individuals meeting all criteria will be enrolled and given a baseline survey to complete.

### Randomization (Phase 2 only)

After baseline measures are completed and verified, participants will be randomly assigned to either the treatment (SYH) or control (AHA MyLifeCheck) group. Stratified permuted block randomization will ensure balance on age (18-27 vs. 28-39) and sex in the two treatment groups.

### Intervention

SYH is a 12-week health coach-delivered program targeting LE8 behaviors alongside stress, social isolation, and loneliness, comprising weekly telephone calls with a health coach. Both phases deliver the same components; the Phase 2 version incorporates refinements from Phase 1.

#### Support Your Heart (SYH)

SYH is comprised of 12 weekly phone call sessions led by a health coach, each lasting 15-20 minutes. Each call opens with a check-in, followed by a co-review of progress on tailored LE8 goals, self-efficacy, and outcome expectations, along with tailored feedback on those constructs. This protocol, adapted from prior health coaching interventions [16,17], integrates factors known to be effective for health behavior change as well as stress, social isolation and loneliness [22–24]. The health coach works with the participant to set individualized goals in three categories: 1) *Focus*, an area to prioritize; 2) *Improve*, an area where enhancement would be beneficial; and 3) *Celebrate*, an area for continued maintenance. The SYH participants will receive a core curriculum addressing stress, social isolation and loneliness, with a new topic each week providing psychological support and skills training for managing time and making lifestyle changes (**Table 3**). To address life stage, calls include questions on barriers and facilitators related to school, work, and family. Given evidence on mindfulness for loneliness, several calls also included a gratitude practice. Health coaches will also review health-related social needs and, when indicated, provide participants with community resource information.

**Table 3:**
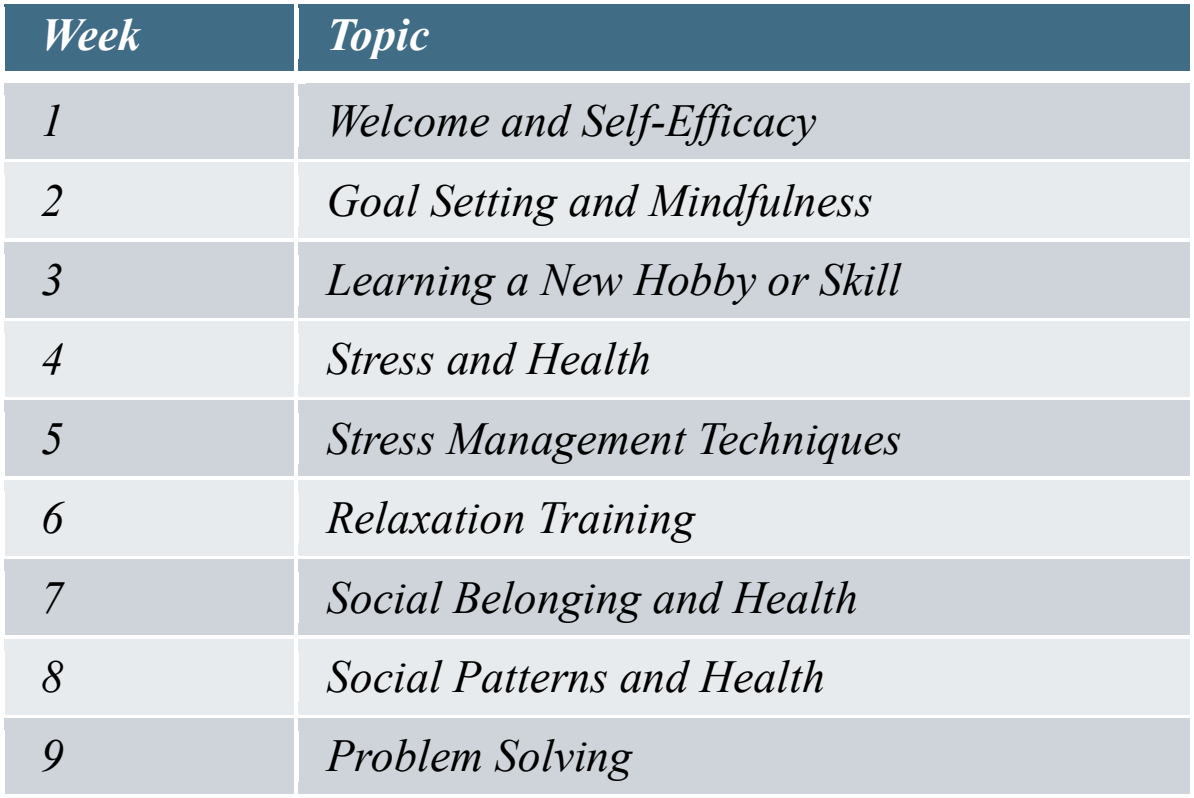
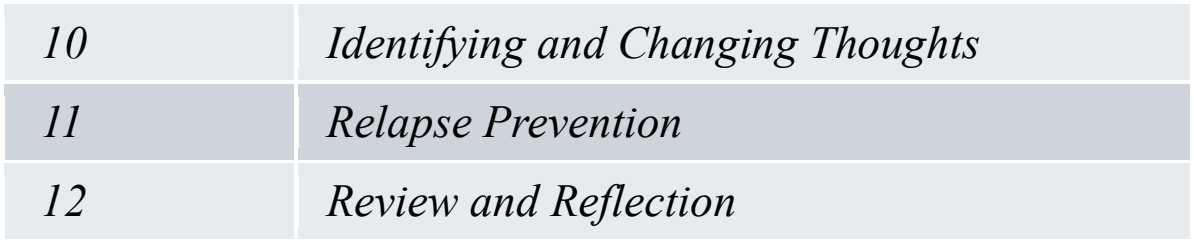
Weekly Educational and Behavioral Topics Delivered Across the 12-Week Support Your Heart (SYH) Intervention Protocol.

For Phase 1, all participants will receive the SYH intervention. In Phase 2, only those randomized to the treatment group will receive the intervention. The control group will receive access to the AHA’s MyLifeCheck web-based tool and AHA resources on each LE8 factor and how they affect heart health.

### Young Adult Health Advisory Council

The YAH-AC (n=10) comprises young adults spanning demographics, work settings and life stages, including recent graduates, current students, and members of the workforce, recruited in partnership with the Associate Dean for Public Health Practice, the Director of the DrPH program, and existing public health student networks. Members receive an annual stipend of $500. The council aims to provide perspective on the community’s health needs; co-develop SYH by reviewing content relevant to LE8, social isolation, loneliness, and stress; meet with the investigative team to integrate feedback into an optimized program; and advise on recruitment messages and channels [25]. Two YAH-AC sessions were conducted prior to study recruitment launch to review and update the marketing materials, recruitment strategy, and weekly session topics. Individual council members were also assigned weekly sessions to review independently for script revisions and other updates. Following Phase 1, the YAH-AC will convene again to review participant feedback on the program and make additional revisions as needed to incorporate findings.

### Treatment Fidelity

The scientific rigor of both Phase 1 and Phase 2 will be further enhanced through the inclusion and measurement of six categories of fidelity: 1) Treatment Design (i.e., standardized number of sessions, based on a theoretical framework); 2) Training of Health Coach (i.e., standardized training by the PI, periodic health coach meetings); 3) Delivery of the Treatment (i.e., protocol and toolkit to ensure delivery adherence, record keeping to ensure intervention dose was delivered, reflective feedback after each call to gather impressions on additional tailoring variables for the future, such as life stage or generation); 4) Receipt of the Treatment (i.e., comprehension survey, and assessment of participants’ skills to perform target behaviors); 5) Treatment Enactment (i.e., frequency and duration of the skills). We will complete qualitative interviews with participants and research team members, asking questions about acceptability, satisfaction, adherence, retention, and social connection comprehension. These overall fidelity metrics will inform the development and implementation of the future fully powered RCT.

### Retention

Several strategies will be leveraged to promote retention. First, participants will be given up to $150 for completing data collection points periodically throughout the study. During the enrollment visit, study staff will discuss the challenges and benefits of participating in a research trial and give participants an opportunity to ask questions before committing to join. Participants will also receive the results of their assessments, including clinical data (height, weight, blood pressure) and point-of-care test results (cholesterol, blood glucose). Finally, skilled staff and health coaches will foster warm relationships and trust with participants throughout the study, using direct communication methods to schedule calls and visits.

### Outcome Measures and Data Collection

Data will be collected at baseline and at 4-week intervals during the program duration (weeks 4, 8, and 12) for Phase 1. For Phase 2, an additional data collection timepoint will be added at week 26 to assess longer-term outcomes.

#### Feasibility and Acceptability

Feasibility metrics will include burden/acceptability, satisfaction, adherence and retention. These metrics will be assessed immediately following the program. Participant burden will be measured using the 17-item Research Participant Burden measure [26], which assesses both psychological and logistical burden. Additional items will be added to specifically assess participant acceptability for a telephone-based program, as this may be a less preferred communication channel. To assess satisfaction, we will administer a modified version of the 8-item Client Satisfaction Survey (CSQ) [27] to evaluate participant satisfaction with the program and health coach. Adherence will be measured by the health coach, (i.e., call length, content covered). The study team will track retention (i.e., whether participants complete scheduled visits).

A staff member (not the health coach) will also conduct qualitative individual interviews with each participant. During these interviews, open-ended questions will assess participant perceptions and considerations for the study team to incorporate prior to both Phase 2 and a fully powered RCT. Sample questions include:

- What did you think of the program overall? Did you face any problems?
- What content did you find most/least helpful? How about the length of the program?
- What were your impressions of the health coach and the weekly phone sessions? Describe.
- What do you think will be important for the study team to consider in the program development?

#### LE8 Metrics

LE8 metrics will be assessed using the surveys and methods as described in the AHA Presidential Advisory report by Lloyd-Jones et al. [7]

##### Sleep

The average number of minutes of sleep, sleep initiation, duration and quality will be assessed using the 12 item Medical Outcomes Study (MOS)-Sleep scale[28].

##### Diet

The 16-item Mediterranean Eating Pattern for Americans (MEPA) tool [29] will be used to assess dietary patterns consistent with the Mediterranean diet which has been associated with heart health, including green leafy vegetables, fish, olive oil.

##### Physical activity

Self-reported minutes of moderate-to-vigorous physical activity (MVPA) will be assessed using the International Physical Activity Questionnaire (IPAQ) [30].

##### Smoking, tobacco, and inhaled nicotine use

Items from the International Tobacco Control Youth Tobacco and Vaping Survey Questionnaire [31] will be used to assess tobacco nicotine use in the last 30 days, 1 year, and 5 years for former users, if applicable. This will be validated by a nicotine/cotinine test via saliva sample.

##### Body Mass Index (BMI)

Weight and height will be measured in duplicate using a digital scale with height measuring rod. Weight will be recorded to the nearest 0.2 kg, while height will be recorded to the nearest 0.1 cm. BMI will be calculated as [weight (kg)/height (m^2^)]. Note: BMI is the only health factor included as a target given the literature regarding self-monitoring of weight and weight management.

*Blood glucose* and *blood lipids* will be measured at all time-points following a 12h overnight fast. Point-of-care samples for HbA1c and Non-HDL cholesterol will be taken via blood draw, which have been validated within clinical ranges. Non-HDL cholesterol will be calculated by subtracting HDL cholesterol levels from the total cholesterol level.

*Blood pressure* will be measured in triplicate using a digital reader. Participants will sit quietly for five minutes prior to measurement, and the average SBP and DBP will be calculated from the three measurements.

#### Psychosocial Factors

##### Health-related social needs and social/community context

. The Centers for Medicare & Medicaid Services screening tool [32] will be used as recommended by the ACC/AHA guidelines[33] to assess five health-related social needs: housing, food insecurity, transportation, utility service assistance, and interpersonal safety. We also will assess neighborhood social and physical activity environment (cohesion, social capital, walkability, safety) [34,35].

##### Screen Time

Screen time will be measured through a self-reported scale [36]assessing both primary and background screen usage across weekdays, weeknights, and weekends.

##### Perceived health and mental health

The Centers for Disease Control and Prevention’s Healthy Days Measures [37] will be used to assess self-ratings of general health and frequency of feeling physically or mentally unhealthy. Three questions will be included: “*Now thinking about your mental health, which includes stress, depression, and problems with emotions, for how many days during the past 30* *days was your mental health not good*?”; “*Would you say that in general your health is; Excellent, Very good, Good, Fair or Poor*?”; and “*Now thinking about your physical health, which includes physical illness and injury, for how many days during the past 30 days was your physical health not good*?”

#### Loneliness

Three-Item Loneliness scale [38] will assess feelings of isolation, being left out, and lack of companionship. It has been used to examine the relationship among these factors and CVD risk.

##### Social isolation

A four-item score from the Duke Social Support Index [39] measuring social interaction will assess frequency and contact with members of a social network including friends, neighbors and relatives. Items will cover in-person, digital, telephone and group contacts.

##### Stress

The 10-item Perceived Stress Scale [40] will be used to assess perceived stress.

##### Self-efficacy

Self-efficacy will be assessed in two ways. The first will be with the General Self-Efficacy scale [41], a 10-item measure in which participants rate their general confidence for coping with life demands, using a 4-point Likert scale. Additionally, domain specific self-efficacy for each of the LE8 goals and stress management will be assessed using a 1-item measure adapted from previous health behaviors study [19,20].

##### Outcome expectations

Participant perceptions of positive and negative anticipated consequences of engaging in LE8 health behaviors will be assessed using on an adapted 11-item measure [42]. Participants will report, using a Likert scale (1: not at all to 5: very much) positive anticipated consequences (e.g., “Heart health behaviors will help me reduce tension”) and negative anticipated consequences (e.g., “Heart health behaviors will take too much of my time”).

### Data Management and security

All participant data will be entered into a secure, customized REDCap database, a web-based application tailored to support online data capture for research studies and operations. Relational logic checks for out-of-range values and internal consistency are run periodically. Additional study data is stored on a HIPAA-secure platform, and identifiable material is accessible only to the principal investigator, study staff, and auditing personnel. A tracking system in REDCap captures screening responses, visit attendance, questionnaire completion, and engagement with study materials. We dispose of residual bio samples not stored for future use in biohazard containers.

### Statistical analysis

For both Phases 1 and 2, we will also describe baseline clinical and demographic characteristics using mean (standard deviation) or median (interquartile range) for numerical measures and frequency (percent) for categorical variables. For Phase 2, we will present these descriptive statistics overall and stratified by treatment group. For both Phases 1 and 2, we will compute descriptive statistics for the primary outcomes of feasibility and acceptability along with corresponding 95% confidence intervals. We will examine differences between baseline demographic and clinical characteristics for those who complete and those who do not complete the 12-week survey using Cohen’s d for numerical variables and differences in proportions for categorical variables, and we will compute 95% confidence intervals for all effect sizes. We will conduct similar analyses for those who adhere to telephone calls versus those who do not. We will summarize participant burden and acceptability scores, along with satisfaction scores, using means and 95% confidence intervals at week 12.

For secondary LE8 outcomes collected in Phase 2, we will conduct two complementary analyses, acknowledging limitations due to the small sample size and the number of secondary outcomes analyzed. First, we will compute the mean change in each LE8 outcome from baseline to week 12 in each arm and report Cohen’s d for the difference in change scores between arms, along with the corresponding 95% confidence interval. Second, we will fit separate linear mixed-effects models with each outcome at weeks 4, 8, 12, and 26 as the response, including week, treatment group, and the week-by-treatment-group interaction, adjusting for the baseline outcome value. We will also include a random subject-specific intercept to account for correlation between observations from the same subject. We will report model-based differences in mean scores at each week along with the corresponding 95% confidence interval.

### Future clinical trials determination

The results from the pre-pilot and randomized pilot trial will inform a future fully powered randomized controlled trial examining whether the *Support Your Heart* program improves LE8 over a 1-year period compared to Standard AHA materials. Following MRC recommendations and standards to inform this progression [21], the investigative team, consisting of the PI, External Safety Officer, and Statistician, will review the accompanying data to complete the checklist and determine whether acceptable thresholds were met in order to proceed with a larger trial. Components reviewed include recruitment and retention, protocol adherence, participant safety, and outcome data. **Table 4** below summarizes the thresholds for the three-tiered STOP-MODIFY-GO decision process: (1) Intractable issues that are unable to be remedied; (2) Issues to modify and monitor for an upcoming trial; (3) No major issues that hinder proceeding. These threshold decisions will be made as to whether these meet acceptable thresholds for proposing a future randomized controlled trial.

**Table 4.** Progression Criteria and Benchmarks to Assess the Feasibility and Acceptability of the Support Your Heart (SYH) Protocol.

| **Feasibility Category** | **Indicator** | **Threshold and Process Criteria** |  |
|---|---|---|---|
| Recruitment | Average number of eligible participants enrolled and randomly assigned each month | STOP | Less than 1 |
|  |  | GO | More than 5 |
| Retention | Proportion completing outcome measures | STOP | Less than 25% |
|  |  | GO | More than 80% |
| Protocol Adherence | Average number of telephone sessions attended | STOP | Less than 3 |
|  |  | GO | More than 8 |
| Safety | Proportion of participants experiencing severe adverse events | STOP | More than 50% |
|  |  | GO | Less than 5% |
| Burden of data collection (quant) | Proportion of baseline measures completed | STOP | Less than 30% |
|  |  | GO | More than 70% |

### Adverse Events reporting and management

Risks to participants are judged to be minor. To reduce the risk of discomfort or injury from physical activity, participants receive instruction on stretching, warm-up and cool-down; contraindications are defined in the eligibility criteria; and all participants undergo safety screening before starting, following AHA guidance and ACSM screening guidelines [43,44]. Values falling outside the safety thresholds are re-measured and, if confirmed, trigger notification of the safety officer, participant notification, and facilitation of further care. In the event of a medical adverse event or emergency, the safety officer is alerted, and the participant is directed to medical services for further care. Participants reporting psychological distress receive counseling referrals. Participants are prompted to report unanticipated events at each assessment timepoint, and all adverse events are reported to the IRB and NIH as appropriate.

### Ethical considerations and declarations

The George Washington University Institutional Review Board (IRB) approved the study (IRB IDs: NCR256514 Phase 1 and NCR267733 Phase 2). The content analysis results will be available through a publicly available repository (dbGaP). We will also disseminate them in a peer-reviewed journal and at scientific conferences.

### Status and timeline

No Phase 2 stages have been completed, and participant recruitment for Phase 2 is expected to begin in December 2026 or later. For Phase 1 (the feasibility study), we completed participant recruitment and data collection in November 2026; however, we have not yet analyzed the data, and no results have been generated. We anticipate completing Phase 2 recruitment by April 2027, completing overall data collection by June 2027, and generating final study results by December 2027.

## Discussion

Young adults occupy a period in which cardiovascular risk factors accumulate with lasting consequences, yet few programs are designed for this life stage, and the psychosocial exposures most pronounced in this group are absent from the metrics used to define cardiovascular health. This study addresses both gaps.

The study makes significant contributions. It is among the first cardiovascular health interventions to target social isolation and loneliness in young adults, responding to the gap identified in the 2022 AHA Scientific Statement [15]. It pairs a human-delivered component with a freely available standard-of-care tool, avoiding proprietary devices and licensing costs and permitting later delivery by community health workers.

Results from both phases will determine the initial feasibility and acceptability of SYH as an intervention for improving cardiovascular health among young adults. This pilot study will also inform a future fully powered randomized controlled trial examining whether SYH effectively addresses social isolation, loneliness, and stress while promoting heart-healthy behaviors to support cardiovascular health among young adults at a critical point in their lifespan.

## Data Availability

All data produced in the present study are available upon reasonable request to the authors

## Acknowledgements

We gratefully acknowledge the Milken Institute School of Public Health for providing essential resources, administrative support, and infrastructure that facilitated the design and initiation of this trial protocol.

## Credit authorship contribution statement

**Conceptualization:** Melissa Napolitano

**Data Curation:** Melissa Napolitano, Adam Ciarleglio, Loretta DiPietro, Carmen P. Ortega-Santos

**Formal Analysis:** Adam Ciarleglio

**Funding Acquisition:** Melissa Napolitano, Loretta DiPietro, Carmen P. Ortega-Santos

**Investigation:** Melissa Napolitano, Erika Coronel, Tim Oneall, Megan Jones, Dana Hergenrother, Loretta DiPietro, Carmen P. Ortega-Santos

**Methodology:** Melissa Napolitano, Adam Ciarleglio, Loretta DiPietro

**Project Administration:** Melissa Napolitano, Loretta DiPietro, Carmen P. Ortega-Santos

**Resources:** Carmen P. Ortega-Santos

**Supervision:** Melissa Napolitano, Loretta DiPietro, Carmen P. Ortega-Santos

**Writing – Original Draft:** Carmen P. Ortega-Santos

**Writing – Reviewing and Editing:** Melissa Napolitano, Adam Ciarleglio, Erika Coronel, Tim Oneall, Megan Jones, Dana Hergenrother, Loretta DiPietro

## Data availability

No data were used for the research described in the article.

